# Toward implementation of broadly neutralizing antibodies for HIV prevention

**DOI:** 10.64898/2026.12.08.26369968

**Authors:** Zoe Moodie, Shelly Karuna, Pallabi Deb, Susan Buchbinder, Hyman Scott, Philip Andrew, Carissa Karg, Srilatha Edupuganti, Michele Andrasik, Gail B. Broder, Jonathan P. Lucas, Kevin Gillespie, Maija Anderson, Alison Ayres, Luciana Kamel, Ethel Kamuti, Annet Davis, Rafael Gonzalez, Nina Marie G. Garcia, Kimberly Louis, Jennifer Hanke, Estelle Piwowar-Manning, Delivette Castor, Sufia Dadabhai, Lynda Stranix-Chibanda, Fatima Laher, Robinson Cabello, Brett Gray, Brenda Hoagland, Valeria D. Cantos, Jorge A Gallardo-Cartagena, Catherine Orell, Nyaradzo M. Mgodi, HVTN 703/HPTN 081 and HVTN 704/HPTN 085 Study teams

## Abstract

**Introduction:** The Antibody Mediated Prevention (AMP) trials enrolled 4623 participants to receive 10 intravenous VRC01 or placebo infusions (one infusion every 8 weeks over 72 weeks). Implementation science informed the design and rollout of these broadly neutralizing antibody (bnAb) efficacy trials, in preparation for scaling HIV prevention bnAb regimens if proven efficacious.

**Methods:** Multiple strategies were applied to improve implementation outcomes. Community engagement helped address infusion acceptability, feasibility, and reach among high HIV incidence populations. Rapid Process Improvement of infusion visit workflows enhanced operational efficiency, feasibility and acceptability. Standardized data collection and analysis procedures were utilized to characterize enrollment, retention and adherence rates, and infusion and visit durations.

**Results:** Trial enrollment demonstrated extensive reach, with the demographic composition of participants reflecting priority populations for HIV prevention. Acceptability, feasibility and fidelity were indicated by high proportions of completed infusion visits, >98% across both trials over the first 4 infusions with little decline by the final infusion. Non-infusion visit completion was somewhat lower, though higher at the final month 24 visit than in the contemporaneous vaccine efficacy trial, HVTN 702.

**Conclusions:** Systematic implementation planning enabled the successful large-scale intravenous delivery and evaluation of VRC01 for HIV prevention across 46 sites in 11 countries. Our findings support the utility of implementation science strategies in complex clinical trials and demonstrate that IV bnAb administration is feasible and acceptable across diverse high-priority communities. This underscores the potential scalability of the approach as long-acting combinations of bnAbs advance through the HIV prevention pipeline.

Clinical Trial Numbers: NCT02716675 and NCT02568215

## Introduction

Effective HIV prevention currently includes antiretroviral-based pre-exposure prophylaxis (PrEP), condoms, and voluntary medical male circumcision ^1–3^. However, priority populations in the United States (US), South America, and eastern and southern Africa continue to experience disproportionate HIV incidence, underscoring the limitations of existing approaches ^4–6^. Some populations prefer durable and discreet methods, supporting the development of long-acting products such as passive immunization ^7,8^. Broadly neutralizing antibodies (bnAbs) bind to highly conserved regions of the HIV-1 envelope protein, blocking viral entry into host cells. The HIV Vaccine Trials Network (HVTN)104 phase 1 trial evaluated safety and pharmacokinetics of VRC01 bnAb ^9^, informing the IV regimen that advanced to the phase 2b AMP trials ^7^ of VRC01 (10 or 30 mg/kg) versus placebo infused every two months for 10 infusions. However, the frequency of infusion visits over 32 weeks in HVTN 104 (n=88) posed challenges for scaling up to the AMP trials (n=4623), leading the researchers to apply a robust implementation science (IS) framework that was integral to successful trial execution and carried implications beyond AMP.

A novel prevention strategy like intravenously delivered bnAbs introduced implementation challenges for AMP, including researcher and participant acceptability, infrastructure requirements, and clinical workflow. Addressing these challenges was important given the well-documented translation gap between clinical trial efficacy and population-level effectiveness, which IS is uniquely positioned to address. The implementation strategies developed provide a critical foundation for scaling efficacious bnAb regimens once available.

We applied the Expert Recommendations for Implementing Change (ERIC) taxonomy of implementation strategies ^10–14^ to systematically characterize the strategies employed in the AMP trials and we retrospectively assessed Proctor et al implementation outcomes ^10^. ERIC provides standardized nomenclature for describing and reporting actions supporting the adoption of evidence-based interventions, enabling rigorous cross-trial comparison and informing future scalability of bnAb-based HIV prevention, including combination HIV-1 monoclonal bnAb regimens ^15–19^.

## Methods

### Setting and Study Population

The AMP trials were randomized, double-blind, and placebo-controlled. HVTN 704/HPTN 085 (“AMP Americas/Europe”) was conducted April 2016-December 2020 in the Americas (19 sites in US, 5 in Peru, 1 in Brazil) and Europe (1 in Switzerland) among 18-50-year-old men and transgender persons who have sex with cisgender men or transgender persons (n=2699). HVTN 703/HPTN 081 (“AMP Africa”) was conducted May 2016-March 2021 in eastern and southern Africa (11 sites in South Africa, 3 in Zimbabwe, 2 in Malawi, and 1 each in Botswana, Kenya, Mozambique, and Tanzania) in heterosexual women (n=1924) aged 18-40 years. Both trials enrolled individuals in good general health, not living with HIV, and vulnerable to HIV acquisition ^7,20–22^.

### Ethics Approval

Central and site-specific institutional review boards and ethics committees (IRB/EC) reviewed and approved the AMP trials. IRB/EC of participating Clinical Research Sites (CRS) are listed in Tables S2 and S3. Written informed consent was obtained from all participants.

### Implementation Strategies

Eight implementation strategies were retrospectively mapped to implementation outcomes (acceptability, feasibility, fidelity , and reach), the latter selected to capture enrollment across priority populations.

#### 1. Use evaluative and iterative strategies

Real-time data monitoring dashboards were used to assess site-level enrollment, data management quality, retention, and adherence in each trial to inform fidelity and feasibility. Sites with data quality issues, low enrollment/retention, or adherence challenges were provided additional support from the study team, including additional training and assessments, community engagement, capacity building and technical support. Site needs were assessed before and throughout the trials by readiness surveys and barrier/facilitator assessments of site and regional lab procedures to increase adoption and feasibility. For example, surveys assessed the timeliness of antiretroviral therapy (ART) initiation for trial participants diagnosed with HIV-1, including timeliness of lab confirmation of HIV-1, linkage to care by the sites, and ART uptake.

Throughout the trials, participants were surveyed and interviewed to provide feedback to increase acceptability and reach for future trials.

### Develop stakeholder interrelationships

Extensive engagement with stakeholders, including site staff, community members, local IRB/EC and regulatory authorities, non-governmental and faith-based organizations, and community-based champions supported adoption and reach, using methods described elsewhere^23^. Coalitions of community members, participants, staff from the study sites and HIV Vaccine and Prevention Trials Networks were created through intensive outreach, including activities to generate support and investment in the trials’ success. Meetings provided opportunities to share local knowledge across sites in similar settings. Community outreach included LGBTQ+ venue events, social media campaigns, and culturally tailored materials (e.g., flyers, merchandise, videos), developed with local community members.

#### 2. Train and educate stakeholders

To ensure fidelity, the Networks facilitated protocol trainings and stakeholder meetings in the US, South Africa, and Peru prior to study launch and after the primary results were available for discussion and dissemination. Sites selected local stakeholders to meet for a one-to-two-day study overview with time for questions and recommendations. Invited stakeholders included site investigators, community advisory board and clinic coordinator representatives, and local community members such as primary care providers, religious leaders, NGO and service organization representatives, tribal leaders, and ethics committee members. The Networks provided travel funding to ensure broad representation. Site staff participated in clinical safety trainings in addition to monthly operations calls and bi-annual in-person meetings.

#### 3. Adapt and tailor to context

Several approaches were taken to promote feasibility and fidelity while allowing for local adaptation. Rapid Process Improvement (RPI) and lean thinking ^24^ were applied to improve study visit efficiency (Figure S2). The Regional Medical Liaisons, physician-scientists from and based in the countries conducting the trials applied their expertise in regional infrastructure, standards, guidelines, and cultural norms to provide hands-on implementation support.

Another tailored strategy was the development of an infusion-related reaction (IRR) framework for IRR assessment, management, and reporting ^25^. This effort was informed by consultations (e.g., at annual HVTN meetings and site visits) with clinicians observing the IRRs and with the Protocol Safety Review Team providing guidance.

Additionally, the AMP trials translated the ethical commitment to provide state-of-the-art HIV prevention into ethically guided, operationally feasible, context-specific PrEP access pathways. In the US, where PrEP was licensed and available but access varied, AMP implemented a PrEP Referral Program enabling interested participants to obtain Truvada at no drug cost through CRS referral to independent PrEP prescribers and a mail-order pharmacy (Figure S3); PrEP counseling remained part of risk-reduction counseling during study visits, while clinical decisions about PrEP initiation and monitoring remained with the prescriber. In eastern and southern Africa and in Peru, PrEP was not yet incorporated into public-sector programs. In Africa, PrEP was available through demonstration projects. In Peru, the local team helped establish the PrEP PERU demonstration project ^26^ as a co-located, non-study PrEP access pathway at the AMP CRSs. Truvada was donated by Gilead to several programs and projects, including in the US and Peru, and AMP staff provided counseling and referral during study visits; interested participants could often access same-day PrEP services. In Brazil, Truvada was available through demonstration projects beginning in 2014 and incorporated into the national public health strategy in 2018. In Switzerland, participants accessed PrEP through a nonprofit group. In all settings, HIV testing and safety labs performed through AMP could support PrEP prescribing and refills, reducing duplication, participant burden, and delays, while also ensuring that HIV status was assessed using the trial-specific testing algorithm.

#### 4. Support clinicians

To ensure safety and fidelity, clinicians were provided pre-study and interim training facilitated by HVTN and HPTN operations leaders. Safety training and certification for Basic and Advanced Cardiac Life Support, and/or Advanced Trauma Life Support were provided locally. Myriad materials were developed to support implementation, including Visit Checklists, Antibody-specific Manuals of Operation, and case report forms. Staff provided interactive support to CRS staff for safety oversight, including adverse event (AE) assessment, management and reporting. Additional clinical supervision was provided by the Network Medical Monitor and the Protocol Safety Review Teams.

#### 5. Engage consumers

To enhance understanding of the trial and IV infusions, Network staff developed multilingual informed consent and study product administration materials, including animated videos translated into 12 languages (see Supplement). Print materials, recruitment items, and slide decks further supported community engagement, acceptability and reach. Sites supplemented centrally-developed materials with their own efforts, including local media campaigns. Materials were posted in an online library to facilitate cross-site sharing.

#### 6. Utilize financial strategies

Network funding was accessed for participant travel stipends to ensure feasibility and sustainability of visit attendance, with funding also provided for outreach and education. Stakeholder meetings were held in each study region and stakeholder attendance was financially supported by the Networks to facilitate sustained, authentic engagement.

#### 7. Changes to infrastructure

CRSs were equipped with infusion chairs, infusion pumps, emergency supplies and other efforts to address potential IRRs, including training requirements, and Memoranda of Understanding with advanced care facilities. Site pharmacy staff operationalized the storage and chain of custody of the study bnAb, with site staff implementing RPI recommendations to ensure successful adoption.

Referral networks were built for PrEP and ART initiation access for sustainability across sites. For example, participants could transition to a highly effective PrEP prevention option before their final study visit and be linked to sustained HIV prevention modalities and services outside the trial, thus reducing their HIV acquisition risk following their trial participation. In the US, though no-cost PrEP provision did not extend past trial participation, the prescriber relationship (and clinic/lab monitoring linkage) established to safely access the no-cost mail-order PrEP during the trial could extend well beyond the study, an intentional design element of the program.

### Measures of Implementation Success

*Reach* was quantified as the number and percentage of enrolled participants in each priority population identified by high HIV-1 incidence in UNAIDS and CDC 2016 reports ^27,28^ and by PrEP use.

*Acceptability* was evaluated by the number and proportion of individuals who cited the IV infusion as a reason they did not enroll, by the proportion of completed infusions, defined as the number of participants who received the infusion divided by the number of participants who completed the infusion visit and by the proportion of completed non-infusion visits, defined as the number of participants who completed the visit divided by the number of participants expected.

*Feasibility* and *fidelity* were assessed by the proportion of completed infusions, the proportion of completed non-infusion visits, the duration and pace of enrollment, study discontinuation rates, duration of IV infusions, and rate of IRRs. The duration and pace of enrollment demonstrated participants’ willingness to enroll and sites’ ability to successfully recruit, screen and enroll eligible participants. Proportions of enrolled participants and the retention rates were contrasted between the AMP trials and two corresponding HIV vaccine efficacy trials conducted in similar populations and similar regions (HVTN 702 in South Africa and HVTN 505 in the US). Site selection and slot allocation for these 4 trials were determined in a similar manner, based on multiple factors such as site experience and the complexity and frequency of study visits, thus the comparison of the trials is considered appropriate. During each trial, an interim feasibility analysis was conducted to assess the rate of enrollment once 120 participants completed the week 32 visit.

*Fidelity* was further assessed by study product administration error rates.

### Statistical Analysis

Counts and proportions were used to summarize demographic characteristics, adherence and retention. The Wilson score interval method ^29^ was used to construct 95% confidence intervals (CIs) for proportions, calculated using the scoreci function from the PropCIs package in R. Analyses were performed using R statistical software (version 4.4.2; R Foundation for Statistical Computing).

## Results

### Reach

AMP Africa participants were primarily Black women (98.9%); 16.7% reported transactional sex, 43.5% were aged 18-24 years (the highest HIV incidence age group), and 2.4% reported injection drug use (Table 1). At baseline, participants reported a median of 3 sexual partners in the preceding two months (IQR: 2–6; range: 0–100+). In AMP Americas/Europe, participants were primarily MSM (95.1%), with strong representation of high incidence populations: Black (25.7%) and Latino (20.3%) from US sites, Transgender women (5.1%), Transgender men (0.7%), those aged 18-29 years (60.5%), and people who infect drugs (2.1%). At baseline, participants reported a median of 2 sexual partners in the preceding two months (IQR=1-3, range=0-100+).

**Table 1.** Evaluating Reach in AMP trials by n (%) enrolled for each population associated with high HIV incidence, AMP Africa and AMP Americas/Europe.

| **AMP Africa** |  | **AMP Americas/Europe** |  |
| **Population (all women)** | **Number (%) enrolled** | **Population** | **Number (%) enrolled** |
|---|---|---|---|
| Black | 1902 (98.9%) | MSM | 2554 (95.1%) |
| Reported transactional sex | 322 (16.7%) | Black (US) | 354 (25.7%) |
| Age 18-24 | 837 (43.5%) | Latino (US) | 280 (20.3%) |
| People who inject drugs | 46 (2.4%) | Transgender women | 136 (5.1%) |
|  |  | Transgender men | 19 (0.7%) |
|  |  | Age 18-29 | 1625 (60.5%) |
|  |  | People who inject drugs | 56 (2.1%) |

Baseline PrEP use was self-reported in <1% of AMP Africa participants ^22^. In AMP Americas/Europe, 25.9%, 95%CI=23.2-28.9% and 36.8%, 95%CI=33.7-40.5% of person-years were covered by effective and detectable PrEP, respectively. Effective use was defined by TDF-DP concentrations>1000mol/punch in dried blood spots and detectable use refers to levels above the lower limit of quantitation ^7^. PrEP was primarily accessed by US/Europe-based participants through the study teams’ PrEP Referral Program. In Peru, effective PrEP use covered 2.8%, 95%CI=1.3-4.6% (detectable:5.8%, 95%CI=3.3-8.9%) of person-years. In Brazil, it covered 49.3%, 95%CI=33.2-68.4% (detectable:67.1%, 95%CI=48.6-89.9%) of person-years.

### Acceptability, feasibility and fidelity

Acceptability in the AMP trials was high, with < 3% of screened volunteers reporting not enrolling due to unwillingness to receive IV infusions (Figure 1). Further, enrollment in each trial was completed more rapidly than in HIV vaccine efficacy trials conducted in similar populations, geographic regions, and/or time frames (Figure 2). The rate of enrollment in each trial exceeded expectations ^20,22,30^, indicating acceptability and feasibility of IV infusions for HIV prevention. At the interim feasibility analysis, the study teams instructed all sites to slow enrollment because it was outpacing study product manufacturing timelines.

**Figure 1:**
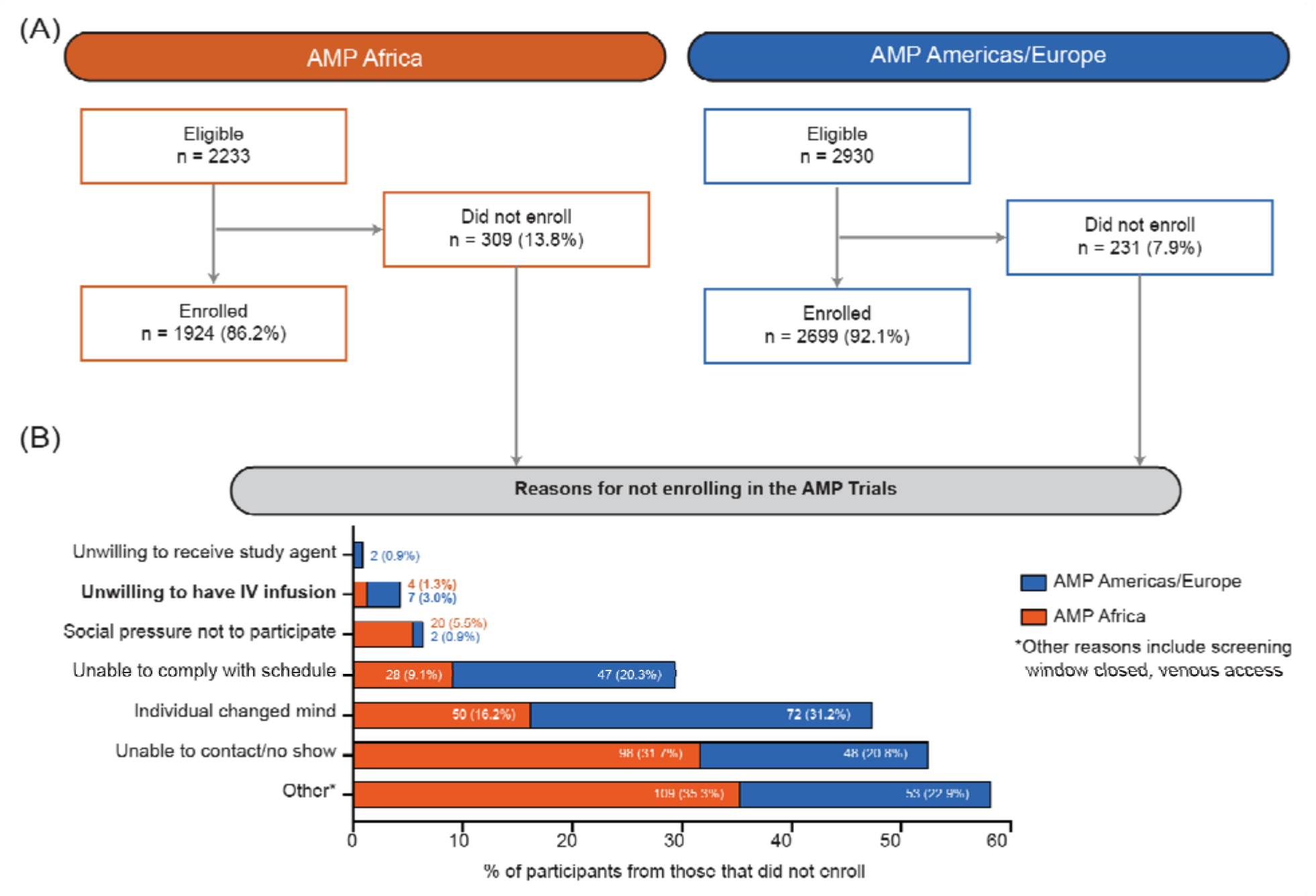
Evaluation of Acceptability: Number of participants enrolled among those eligible (A) and Reasons for not enrolling among those eligible but not enrolled (B) in AMP Africa and AMP Americas/Europe.

**Figure 2.**
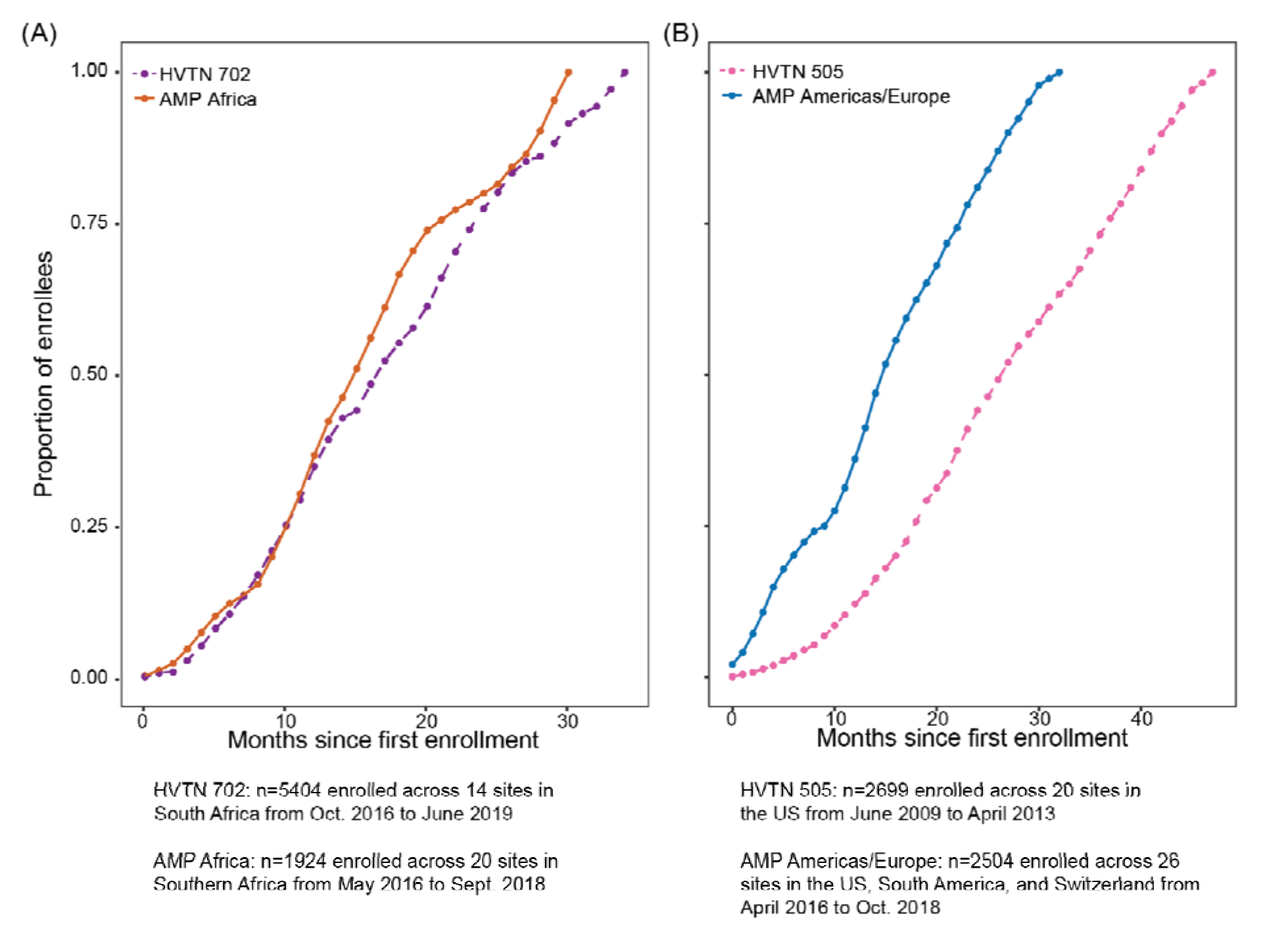
(A) Enrollment in AMP Africa trial contrasted with enrollment in HVTN 702, a contemporaneous Phase 2b/3 vaccine efficacy trial conducted in a similar population in South Africa. (B) Enrollment in AMP Americas/Europe trial contrasted with enrollment in HVTN 505, a phase 2b vaccine efficacy trial conducted in a similar population in the US.

Few participants terminated early due to an AE (1.2% in AMP Africa; 1.5% in AMP Americas/Europe) with <1% terminating early with infusion self-reported as reason (0.8% in AMP Africa; 0.3% in AMP Americas/Europe). Across both trials, inability to contact participants was the most frequently reported early termination reason (29.3% in AMP Africa; 23.7% in AMP Americas/Europe, Figure S4).

Annual retention rates per year in the AMP trials exceeded 90% ^7^, above the 88% median in the National Institute for Health research clinical trials review ^31–34^. In addition, the AMP trials had high rates of completed visits. Over 98% of participants completed each of the first four infusions with little decline by the final infusion (95.6%, 95%CI 94.5-96.5% for AMP Africa and 99.7%, 95%CI 99.4-99.9% for AMP Americas/Europe, Figure 3). Retention was notably higher at the final month 24 visit in the AMP trials (92.1%, 95%CI 90.7-93.3% for AMP Africa; 88.5%, 95%CI 87.1-89.7% for AMP Americas/Europe, Figure 4), than at the month 24 visits in both the contemporaneous vaccine efficacy trial, HVTN 702 (67.4%, 95%CI 66.1%-68.7%) and in HVTN 505, vaccine efficacy trial (76.1% (1807/2373), 95%CI 74.4-77.8%). The observed decline in completed non-infusion visits toward the end of the AMP trial periods was partly due to disruptions caused by the onset of the COVID-19 pandemic.

**Figure 3:**
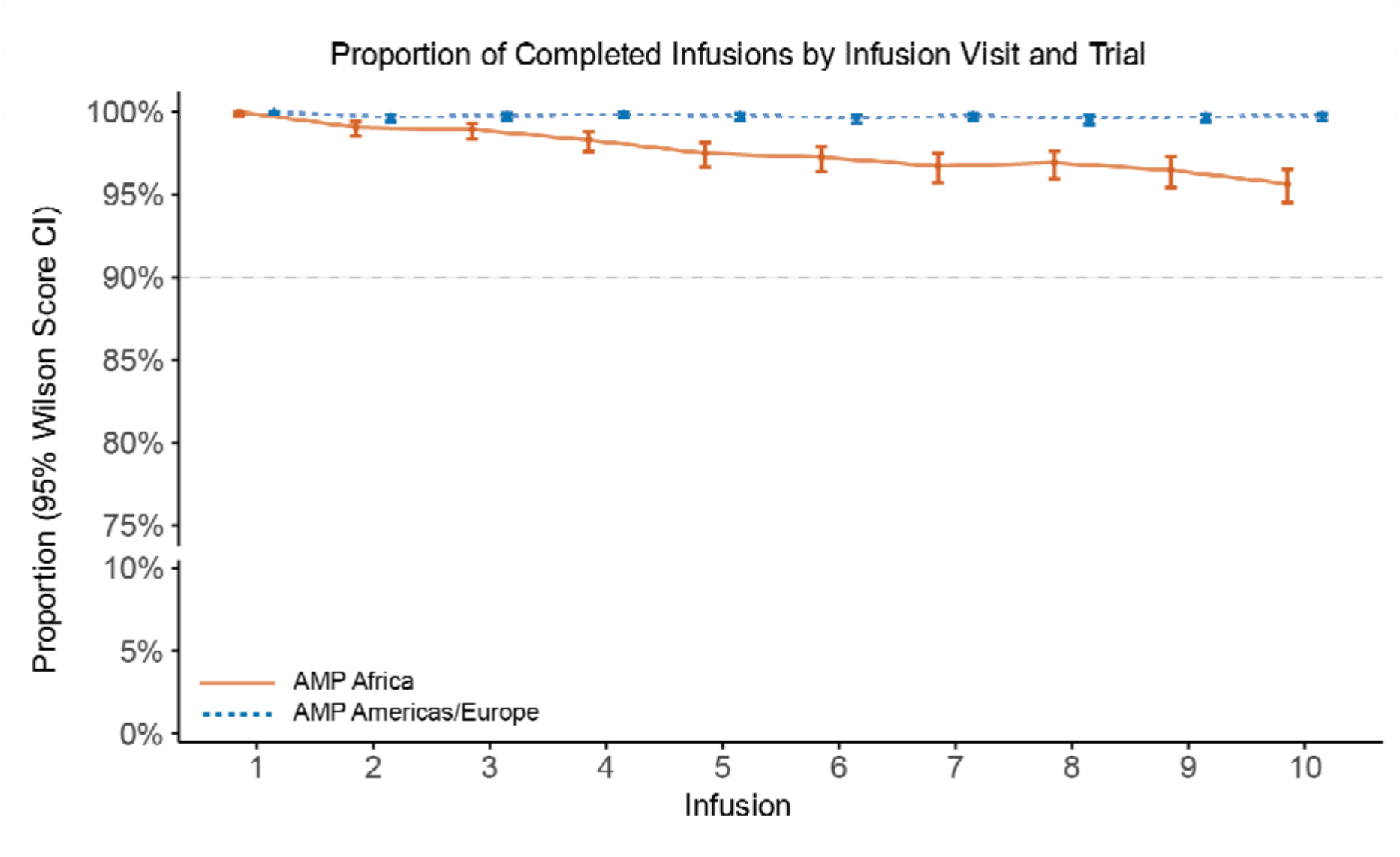
Infusion administration fidelity for each AMP trial. The proportion of completed infusions is defined as the number of participants who received the infusion divided by the number of participants who completed the infusion visit. Dashed line indicates the annual dropout assumed in the sample size calculations for the trials. Error bars represent 95% Wilson score confidence intervals.

**Figure 4:**
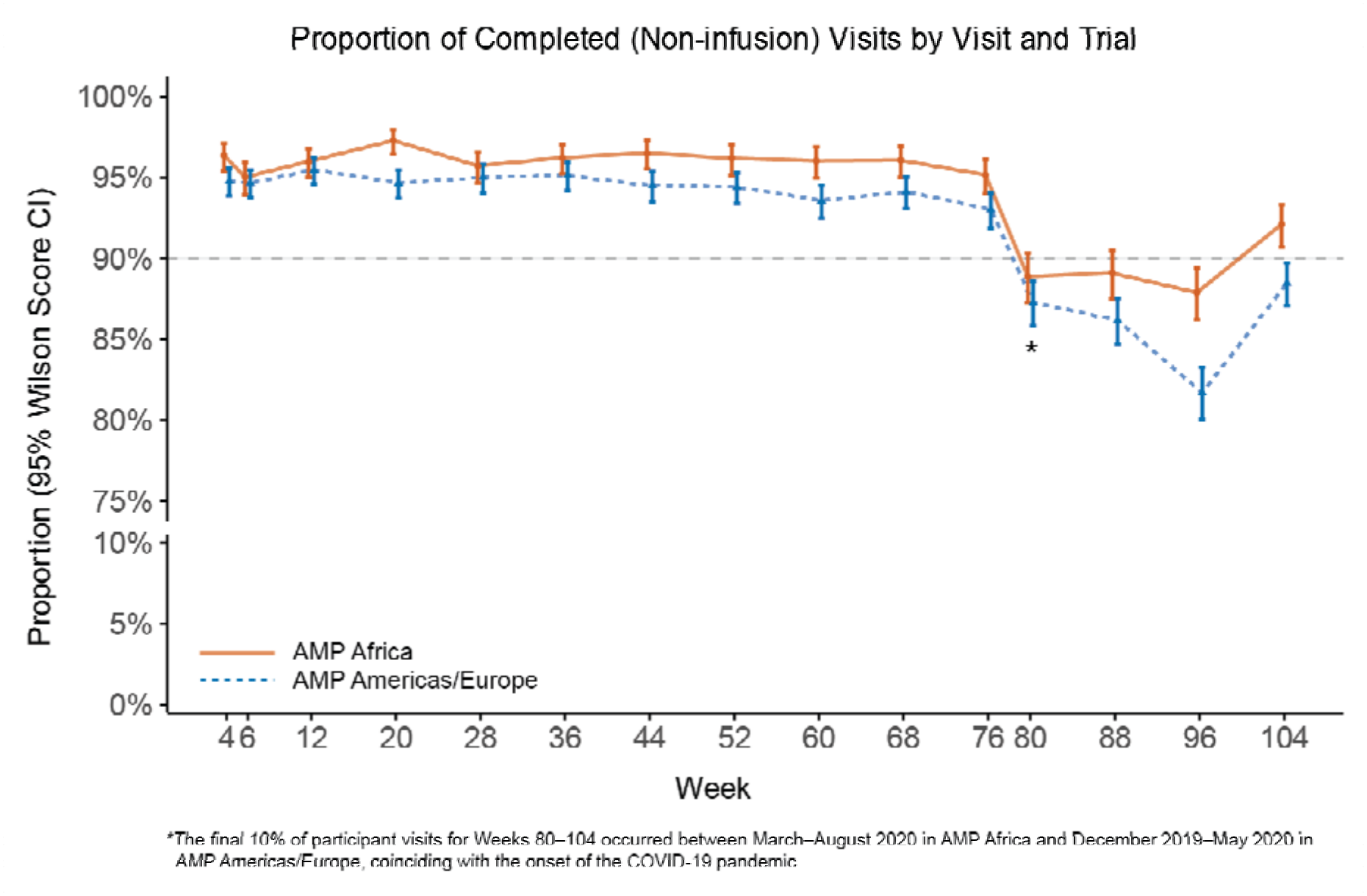
Non-infusion visit completion for each AMP trial. The proportion of completed non-infusion visits is defined as the number of participants who completed the visit divided by the number of participants expected at the visit where participants are expected at a visit based on when they reach the end of the visit window. Participants diagnosed with HIV-1 are not considered expected for a visit post-diagnosis, whereas participants that withdraw from the trial continue to be expected. Gray dashed line indicates the annual dropout assumed in the sample size calculations for the trials. Error bars represent 95% Wilson score confidence intervals.

### Administration fidelity

In <1.2% of the 41,130 AMP infusion visits, the IV infusion was not completed as planned: 456 (1.1%) infusions were not administered, 169 (0.4%) were restarted, and 74 (0.2%) did not administer the total volume (150 mL). Most infusions were administered within the targeted time (∼60 minutes for 1^st^ infusion, ∼30 minutes for subsequent infusions, (Figure S5). Site staff training effectiveness, reflected in high protocol fidelity, was demonstrated by low study product administration error rates in each trial: 0.11–0.15% across all infusions (Table S1).

## Discussion

The AMP trials provided a unique opportunity to study implementation strategies for a novel HIV prevention approach. Applying the ERIC compilation of implementation strategies ^11–14^ and the implementation outcomes framework proposed by Proctor ^10^, we found that IV bnAb delivery was highly acceptable, feasible, and delivered with high fidelity across 46 sites in 11 countries, and that enrollment reached the populations most affected by HIV in each region.

Furthermore, the study clearly reached many who were not already adequately using existing HIV prevention options; for example, particularly in Peru and in Africa, participants received regular counseling and referrals to available demonstration projects offering free PrEP, but effective PrEP coverage remained very low.

Although VRC01 only prevented HIV with neutralization sensitive viruses that constituted a minority of circulating strains, the implementation evidence generated by these trials is consequential. This evidence reduced the significant operational uncertainty around the combination bnAb regimens now advancing through the prevention pipeline, and it speaks to a persistent challenge in the field: the gap between efficacy under trial conditions and effectiveness in routine service delivery. Characterizing this experience in standardized implementation science terms, rather than as trial-specific operational observations, allows the strategies to be compared across studies and transferred to future trials and delivery programs.

In the study teams’ experience, continuous community engagement across all sites helped sustain participation. Educational materials were developed centrally and adapted locally: the Networks provided a flexible menu of assets, including image libraries, logos, videos, print and giveaway materials made available in the languages spoken across the trial settings. Sites tailored these to their local context, in collaboration with community advisory boards and community members, rather than utilizing a fixed template ^23,30^. Translation alone was not treated as sufficient for contextual fit, and materials were reviewed with community advisory boards and community members before use. This combination of centralized production and local adaptation reduced the burden on individual sites while preserving message consistency across sites. Deployment of materials throughout trial participation sustained the trials’ visibility within communities and affirmed participants’ contributions to HIV prevention research. This engagement, coupled with the visit frequency and resulting staff-participant relationships, and the absence of vaccine-induced seropositivity concerns, altogether offer a plausible explanation for AMP retention surpassing that of vaccine efficacy trials in comparable populations and published clinical trial benchmarks ^7,20,22^.

A second set of strategies addressed the feasibility and fidelity of infusion delivery itself. The application of Rapid Process Improvement and lean thinking reduced infusion visit duration and increased potential site throughput, thus improving feasibility and lowering visit cost. Because cost per visit is a material determinant of eventual scale-up, this efficiency gain carries direct programmatic relevance. Regional and central clinicians provided near real-time regionally based support, translating centrally developed protocols into practice adapted to local infrastructure, standards, and norms. In parallel, the development of a structured framework for IRR assessment, management, and reporting ^25^ established a reusable safety infrastructure that is directly applicable to combination bnAb regimens. Fidelity was preserved even as workflows were compressed: study product administration errors remained low, at 0.11% to 0.15% across all infusions, and few infusions failed to proceed as planned. These findings indicate that efficiency and fidelity can be complementary when process redesign is embedded within a supportive facilitation structure.

The trials further demonstrate how equity and sustainability can be operationalized within an implementation model rather than treated as aspirational objectives. Enrollment successfully reached priority populations for bnAbs in each region, i.e., those vulnerable to HIV acquisition who do not use proven prevention strategies even when available. This was especially evident at African and Peruvian sites, where enrolled populations represented those with the greatest unmet prevention need. Each country provided an HIV prevention package suited to its setting, with a pathway to PrEP shaped by local circumstances, and support for timely ART initiation among participants who acquired HIV during the trial. PrEP and ART were provided through site-facilitated linkages to clinic and laboratory resources outside the study, embedding a commitment to the best available prevention and timely treatment access within routine study operations while creating conditions conducive to sustainability by connecting participants to prevention and treatment services they could access after their AMP participation ended.

Our study has several limitations. First, the VRC01 bnAb IV infusion is not a licensable product, although the trials proved the concept that it could protect against acquisition of sensitive HIV strains. Second, implementation determinants and mechanisms were retrospectively characterized using a framework-based approach, thus the pathways linking strategies to outcomes should be regarded as hypothesized rather than empirically established. Reach, acceptability, feasibility, and fidelity were quantified using routinely collected trial data and instruments. Moreover, the favorable outcomes were achieved under resourced trial conditions, including dedicated staff, participant reimbursement, and centralized monitoring, so their transferability to routine service delivery, where such infrastructure is absent, cannot be assumed and warrants prospective evaluation. Given the novelty of bnAbs research, learnings from a resourced trial setting remain highly valuable for establishing knowledge from which to build real-world applications; the study resources helped develop an archive of patient and provider educational and clinical tools to leverage during eventual rollout and scale-up. It is a best practice to conduct implementation science research alongside trials, rather than waiting for proven products and real-world conditions.

## Conclusions

Our experience adds to the literature beyond HIV supporting the feasibility and acceptability of IV infusion therapies ^35–37^. Reducing infusion duration from ∼60 minutes at the first visit to ∼30 minutes at subsequent visits did not increase the IRR rate and was associated with favorable client and provider acceptability, improved regimen feasibility and lower delivery cost. This is pertinent to the repeated dosing that combination bnAb regimens will likely require. As the field moves toward long-acting combinations and, ultimately, other possible delivery approaches such as subcutaneous self-administered bnAbs, the specific logistics of IV delivery may become less central. The underlying implementation strategies, however, will likely remain relevant, since community engagement, stakeholder partnerships, culturally tailored education, and iterative process improvement are largely independent of the route of administration. More broadly, embedding implementation science within the efficacy trials themselves, rather than deferring it to “Phase IV” trials or post licensure rollout, allowed these strategies to be specified, applied, and refined. This provides a transferable model to shorten the pathway from demonstrated efficacy to equitable, accessible, and feasible prevention for the next generation of HIV prevention products.

## Authors’ contributions

Conceptualization: ZM

Data curation: AA, KG

Formal analysis: ZM, KG

Investigation: ZM

Methodology: ZM

Project administration: CK, PA, AA, NMM

Supervision: ZM, NMM

Visualization: ZM

Writing – original draft: ZM, SK, PD, SB, PA, CK, MAndrasik, GBB, JPL, KG, NMGG, DC, JAGC, NMM

Writing – review & editing: All authors

## Acknowledgements

The authors gratefully acknowledge HVTN 703/HPTN 081 and HVTN 704/HPTN 085 study participants, clinical research sites, community advisory boards and study teams for their dedication and contributions.

## Disclaimer

The content of this manuscript is solely the responsibility of the authors and does not necessarily represent the official views of the National Institutes of Health.

## Data Availability Statement

The data that support the findings of this study are openly available in Harvard Dataverse at https://dataverse.harvard.edu/dataverse/amptrials.

## Supporting Information

Supporting Information file 1: Title of Supporting Information file Information on file format. Brief description of file content.

