## Supplementary Materials for "Toward implementation of broadly neutralizing antibodies for HIV prevention"

**Supplementary Text**

**Rapid Process Improvement (RPI) for AMP Infusion Visits**

Prior to the AMP RPI, the duration of an infusion visit to administer bnAbs in a Phase 1 HVTN clinical trial (HVTN 104) evaluating the same bnAb administered in AMP was 4.5 to 5 hours, permitting approximately one infusion visit per day at a participating clinical research site (CRS) ^1^. Delivering 10 infusions (one infusion given every two months for 10 total infusions over 22 months) to over 4,600 AMP trial participants across 47 sites in four regions (North America, South America, Europe, and sub-Saharan Africa) would require a significant expansion of capacity to avoid low or slow enrollment, poor retention, and high costs.

Lean thinking principles ^2^ were applied to develop a standardized process that would minimize waste and wait times, maximizing value to trial participants and site staff. The initial step of the RPI observed the current practice of infusion visits at 2 CRSs to create a detailed process flow. Next, a Management Guidance Team, including trial sponsor and protocol team leadership, was convened. The team finalized a project charter and set the following objectives: (i) reduce infusion time visits from 5 to 1.5 hours and (ii) increase the number of visits from 1 to 4 per day. The team also agreed on implementation and auditing plans. A 4.5 day RPI workshop was convened with representatives from: US CRSs (clinic coordinators, clinicians, and pharmacists); the Division of AIDS (DAIDS) funder and trial Sponsor (pharmacist and program officer); and the Clinical Trials Networks’ (HVTN & HPTN) leadership and operations specialists (clinical trials operations, clinical safety, lab program, program management and finance); among others. The workshop began with an introduction to lean thinking and then asked attendees to review the current infusion visit process flow, itemize issues and concerns, envision and document a new process, and address outstanding issues and concerns. Key outcomes & decisions included: (i) prepare infusion in advance of visit; (ii) reduce infusion duration from 60 to 30 minutes after first infusion; (iii) substantive post-infusion observation period required only at first infusion; and (iv) use computer-assisted self-interviewing (CASI) for all questionnaires with a maximum 15-20 minute duration. The standard workflow for a post-infusion visit is provided in Figure S1. The RPI was implemented at sites through the provision of standard workflow documents for enrollment and post-enrollment infusion visits and a video (<https://vimeo.com/169721104/a0c371cc8c>) to illustrate the new process. Infusion logistics provided by HVTN/HPTN included a list of infusion and medical emergency supplies and information on how to provide a comfortable infusion set-up at a CRS. The CRSs identified pump vendor regional trainers who addressed IV insertion, drawing blood from an IV line, and pump programming, and who provided onsite training and real-time support for clinics’ first infusions. The cost savings of the RPI to the HVTN 703/HPTN 081 trial was estimated to exceed $7M based on the projected reduction in average clinic time.

**Community Engagement Strategy**

The AMP Studies’ community engagement (CE) program developed and implemented a strategic plan to facilitate meaningful community representative involvement at every stage of the research process. Community members contributed to concept development, protocol design, implementation, and the dissemination of results, offering guidance on engagement strategies and recruitment and retention approaches. Rooted in Community‑Based Participatory Research (CBPR) principles, the program embedded community perspectives across multiple layers, including through community representation on the protocol teams, site‑level community advisory boards (CABs) and community educators, protocol‑specific community working groups, and consultations with civil society partners. This structure strengthened research literacy, fostered genuine two‑way communication, and enhanced both the scientific rigor and community relevance of the AMP Studies. Engagement activities included stakeholder consultations, webinars, and presentations in scientific and community settings. Together, these coordinated efforts created a comprehensive framework that kept community voices central and ensured they shaped the research lifecycle.

CRS community educators and recruiters (CERs) worked closely with local stakeholders to design and deliver educational strategies that clearly explained the AMP research studies in ways that resonated with each community’s culture, language, and lived experience. Their role extended beyond information‑sharing: CERs helped communities understand the difference between research and clinical care, ensured that incentives and standard‑of‑prevention services were appropriate and non‑coercive, and surfaced concerns that signaled potential social harms. They also served as ethical stewards at the site level, helping ensure that informed consent was not limited to presenting information but instead was freely given by and representing genuine understanding from trial participants. Through this work, CERs acted as a bridge between researchers and community members, strengthening trust, promoting transparency, and supporting the ethical and culturally grounded conduct of the AMP Studies.

CABs played a central role in strengthening partnerships between researchers and the AMP communities by offering structured, ongoing input at every stage of the research process. Made up of diverse community members with lived experience, professional expertise, and/or connections to local organizations, CABs provided critical guidance on trial design, informed consent, recruitment strategies, participant protections, study materials, and ethical or operational issues that influenced study implementation. They also helped researchers understand community priorities, surfaced concerns, and addressed misinformation before it undermined community trust. CABs recruited and oriented new members continuously, met regularly with research staff, and received support and compensation to facilitate meaningful participation. While CABs were a cornerstone of the AMP community engagement strategy, they were most effective when paired with additional strategies including consistent communication, collaborative planning, community trainings, local events, and long‑term partnerships that built community capacity, strengthened trust, and ensured the research was responsive to the people it aimed to serve.

Developing sustained relationships with community members was a shared responsibility of CRS leaders, CERs, and CAB representatives, who created and implemented site‑specific community engagement work plans (CEWPs) to ensure broad support for the AMP Studies. Each CEWP outlined how the CRS would provide community education, conduct community assessments, set measurable goals, address potential social harms, and monitor progress. Each site also set also a budget for community engagement and CAB activities that was negotiated with the Network fiscal teams. CEWPs were developed collaboratively by site staff members, required CAB review and the opportunity for community members to provide feedback, and were approved by the CRS principal investigator before submission; they were required for initial site activation and were updated annually. CERs were responsible for local implementation, and network CE program staff monitored implementation and progress toward stated objectives. CERs also participated in routine virtual meetings with study team leadership and operations center CE program staff to share updates, track progress, and exchange lessons learned across CRSs.

**Examples of informed consent, infusion and animated videos:**

AMP Infusion Visit Video 2.0 (English): <https://vimeo.com/169721104/a0c371cc8c>

AMP Infusion Visit Video 2.0 (Portuguese): <https://vimeo.com/169721103/aae5885e0c>

AMP Informed Consent Video (English): <https://vimeo.com/174564632/1010634892>

Animated AMP Trial videos (English, Swahili): <https://vimeo.com/channels/1111449>

Animated AMP Trial videos (English, Sotho, Zhosa, Zulu): <https://vimeo.com/channels/1111445>

Animated AMP Trial videos (Spanish): <https://vimeo.com/channels/1226710>

**Figure S1**: Rapid Process Improvement streamlined infusion visit procedures to reduce infusion visit duration from 4.5-5 hours with 1 visit per clinic per day to 1.5 hours with at least 4 visits per clinic per day. For example, questionnaires, counseling, and other non-infusion activities were conducted during the infusion whenever feasible to reduce idle time and thereby increase visit efficiency.

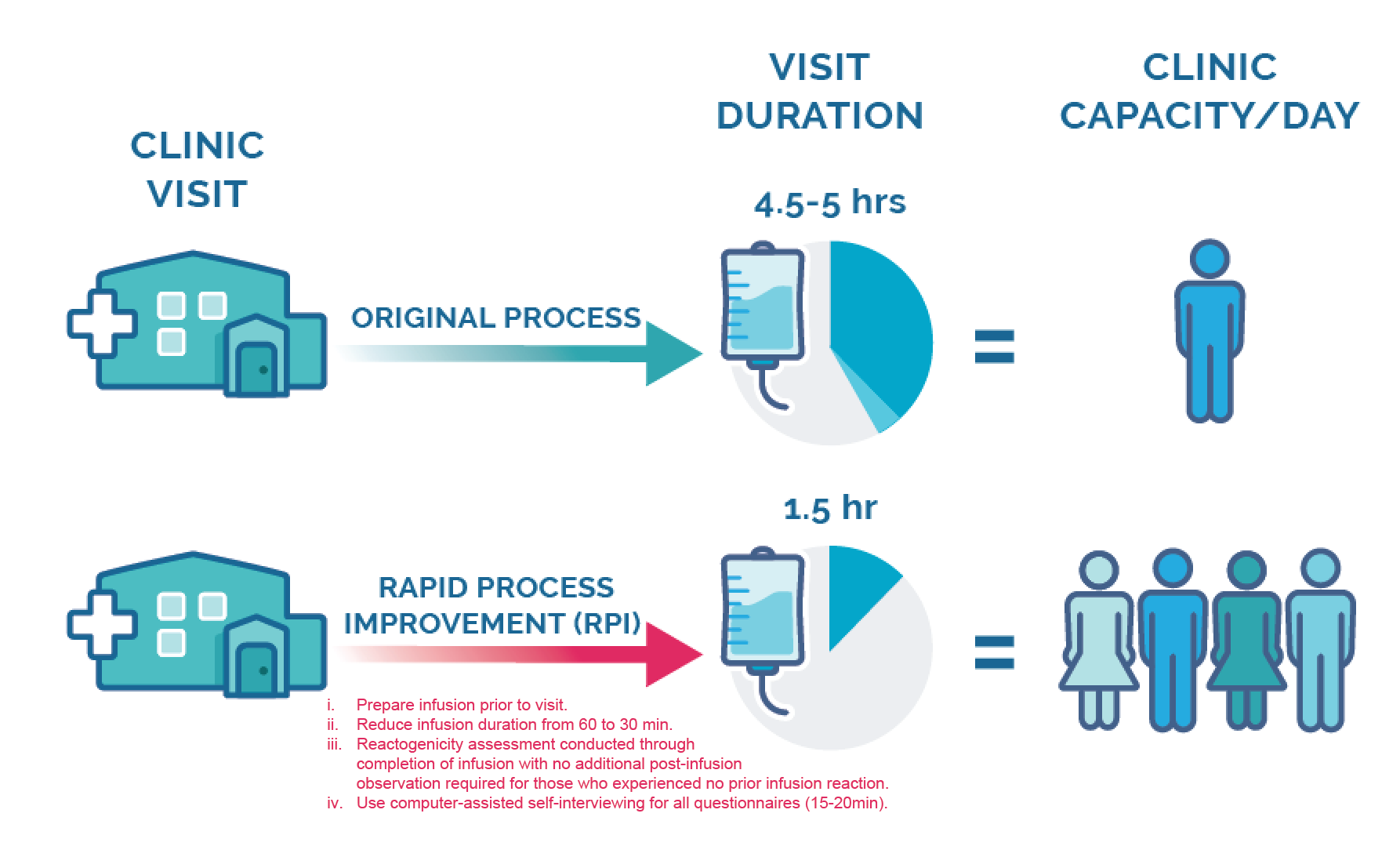

**Figure S2. Standard workflow for post-enrollment infusion visit in the AMP Trials.**

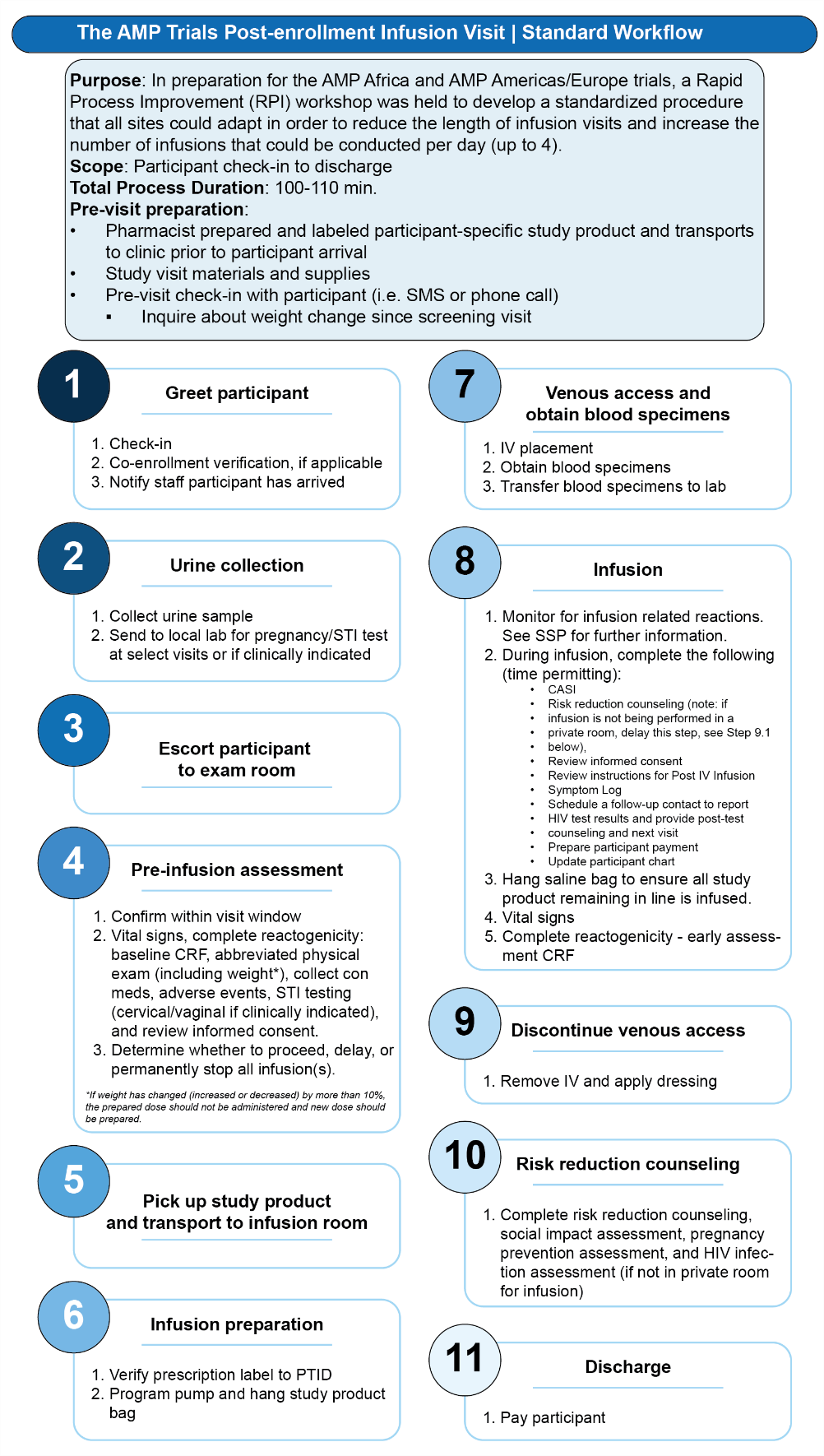

**Figure S3: HVTN 704/HPTN 085 PrEP referral Program**

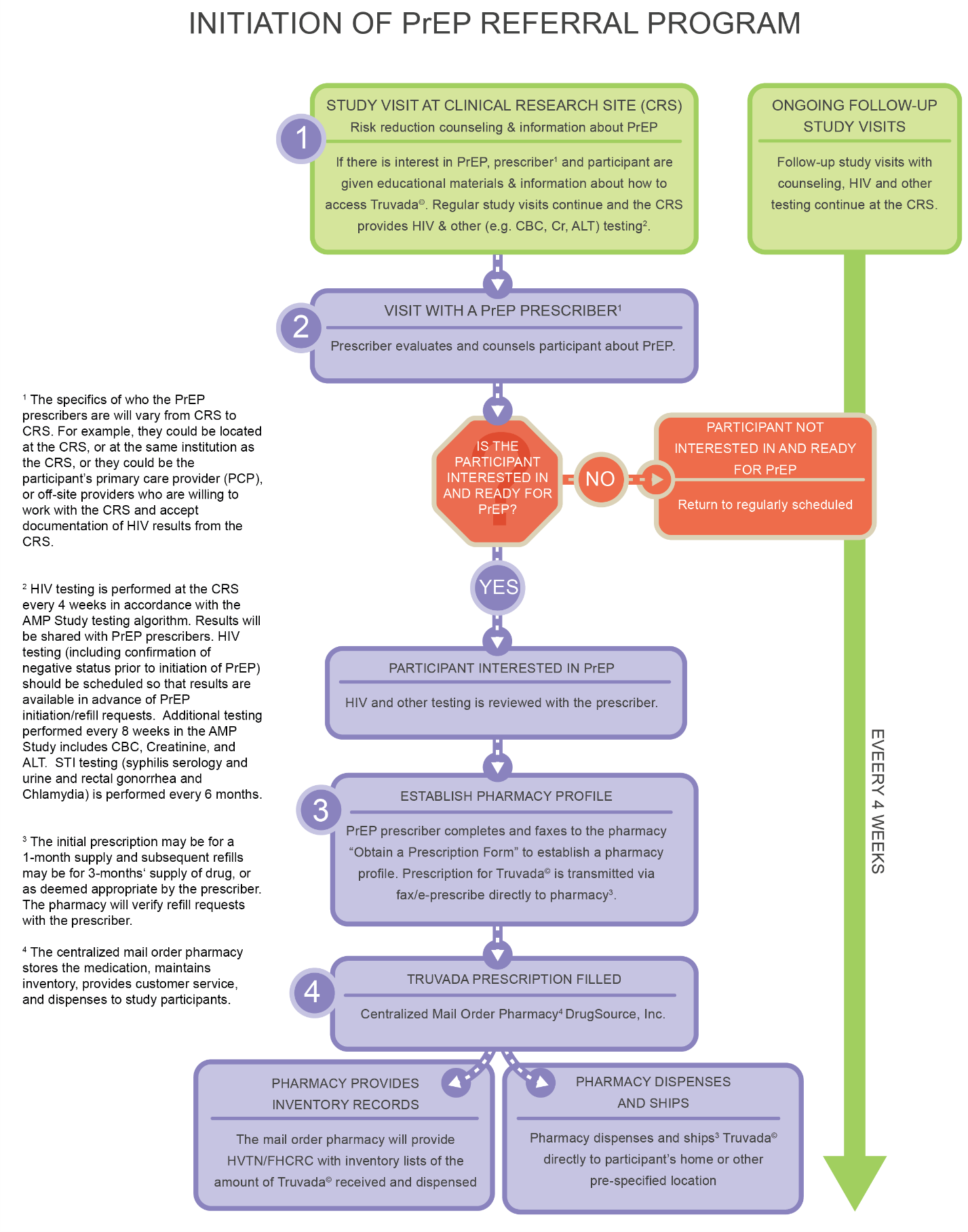

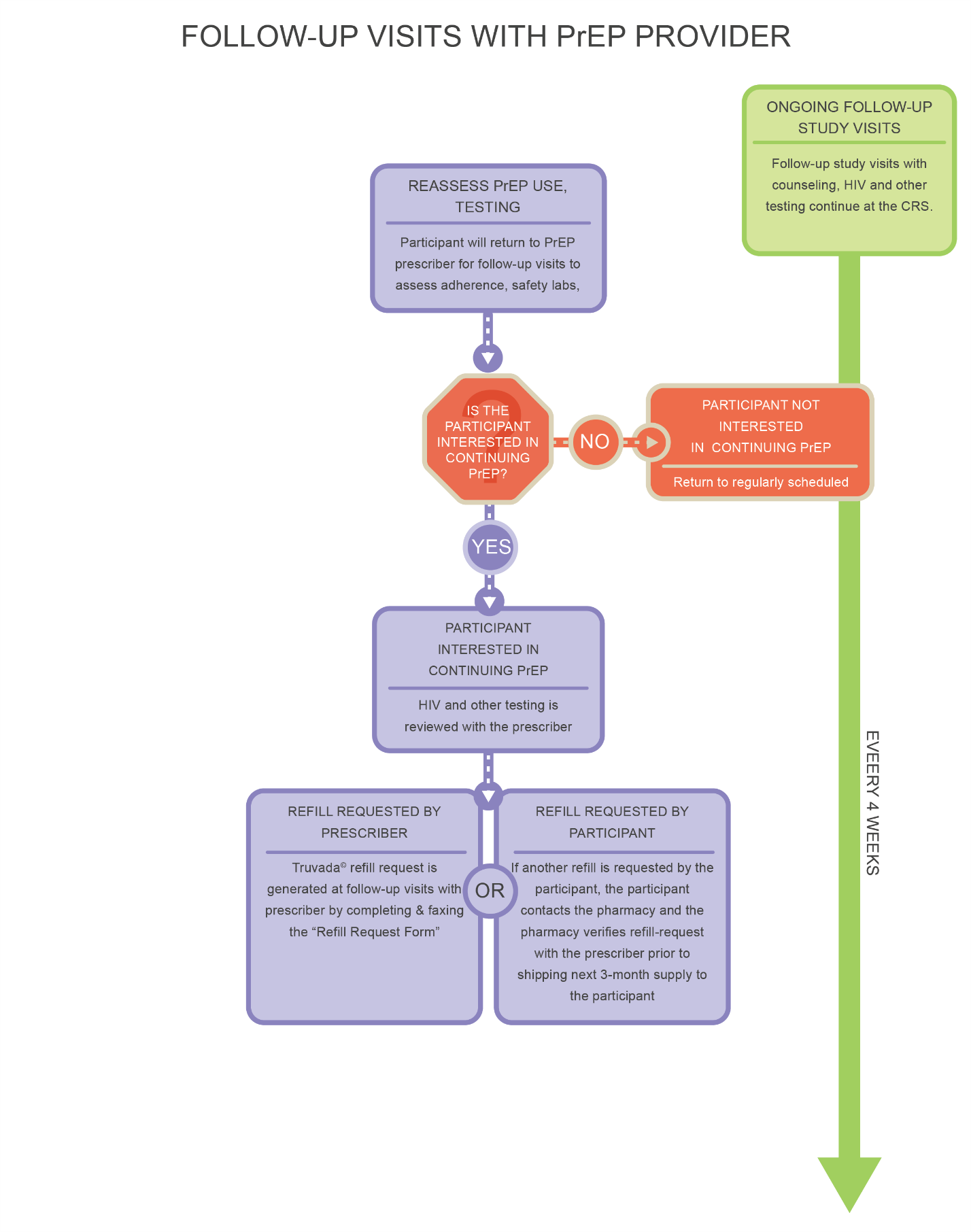

**Figure S4: Reasons for early study termination in AMP Africa and AMP Americas/Europe**

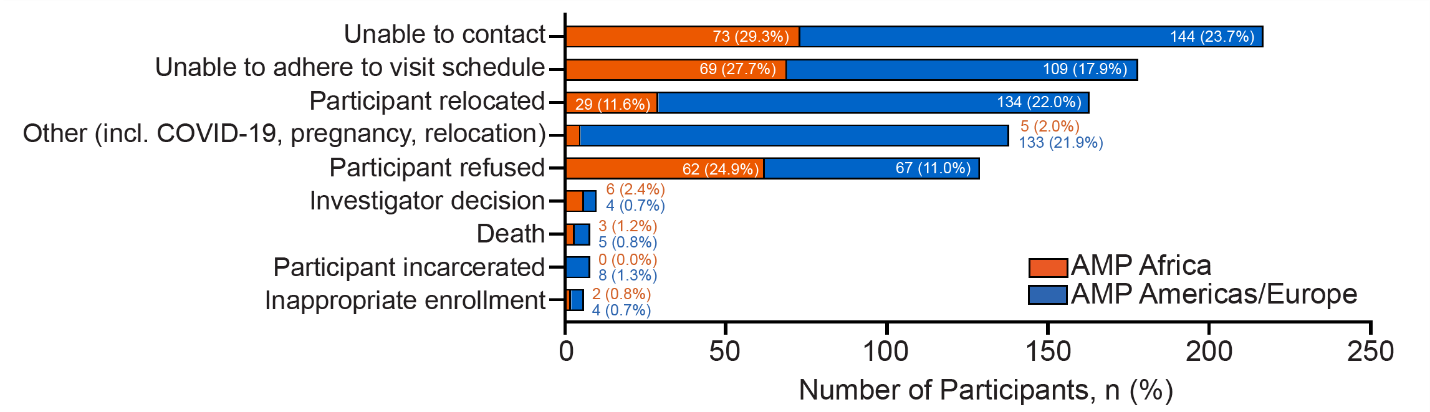

**Figure S5: Duration of IV infusions in the AMP trials.** The targeted times were ~60 minutes for 1^st^ infusion and ~30 minutes for subsequent infusions. Each point represents the duration of an individual infusion with box plots displaying the distribution of infusion duration with medians indicated by midlines; the ends of the boxes denote the 25th and 75th percentiles, and the whiskers extend to the most extreme data points that are no more than 1.5 times the interquartile range (the height of the box) or, if no value meets this criterion, to the data extremes.

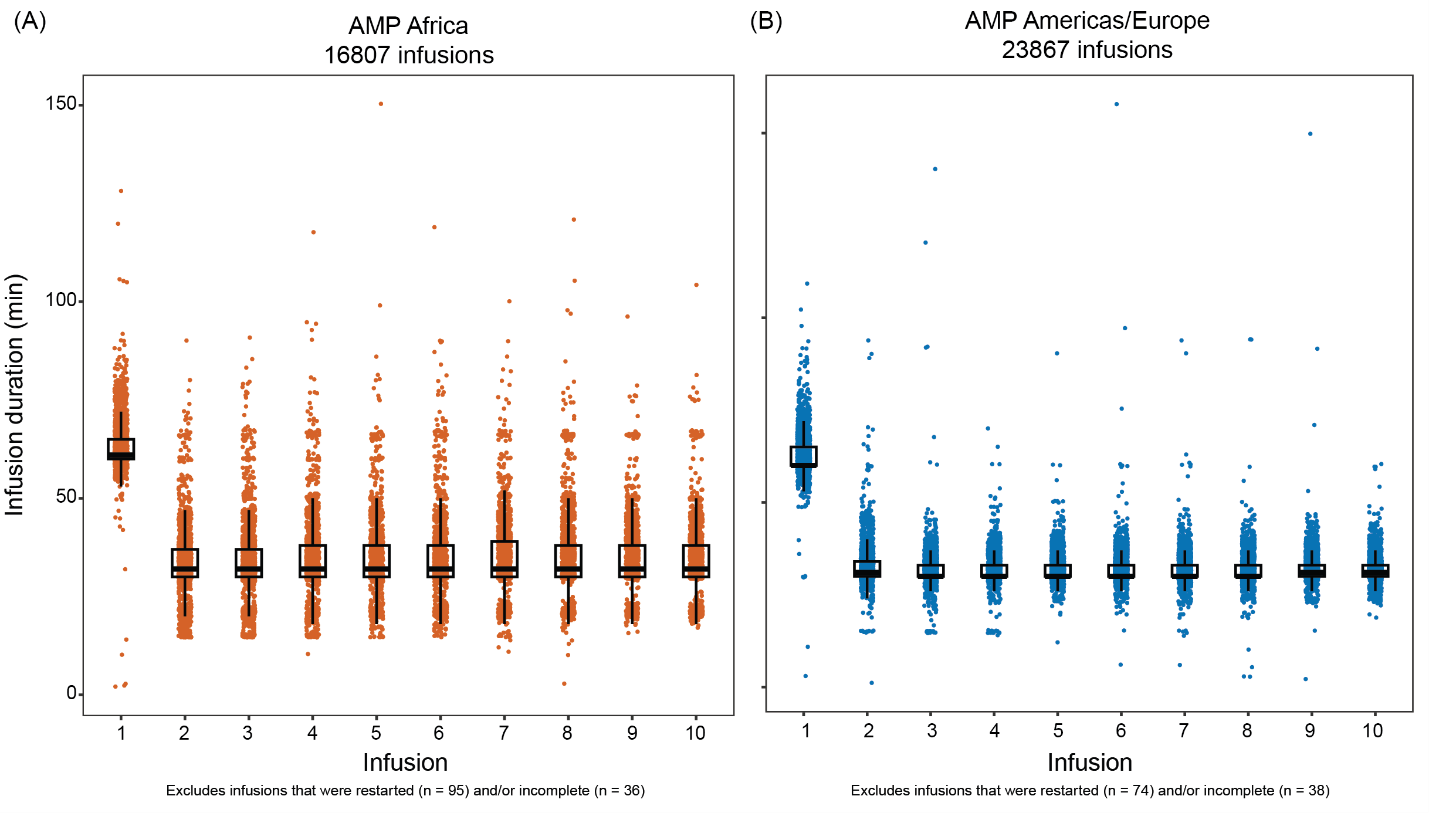

**Table S1: AMP Trial Implementation Strategies Mapped to the Proctor et al. Implementation Outcome Framework**

| **Implementation Strategy** | **Determinants (Barriers/Facilitators)** | **Mechanism**  **(AMP Activity)** | **Implementation Outcomes** | **Health/Client Outcomes** |
| --- | --- | --- | --- | --- |
| **ERIC Strategy: Develop quality monitoring systems** | | | | |
| Real-time performance tracking and adaptive site management | Variability in site-level enrollment and retention capacity; need for early identification of underperforming sites | Real-time data monitoring dashboards; site-level enrollment, retention, and adherence monitoring | **Feasibility**: Enrollment rates (Fig. 1); accrual rates exceeded projections ^1,3,4^; High infusion and non-infusion visit completion rates (Figs. 5, 6); Low rates of study discontinuation:  AMP Africa: 265/1924 (13.77%, 95%CI=12.30-15.39%)  AMP Americas/Europe: 424/2699 (15.71%, 95%CI=14.39-17.13%)  **Fidelity**: Low study product administration error rates over total number of administered infusions:  AMP Africa: 18/16807 (0.11%, 95%CI=0.07-0.17%)  AMP Americas/Europe: 36/23867 (0.15%, 95%CI=0.11-0.21%) | Timely identification of infusion-related reactions via near real-time safety monitoring |
| **ERIC Strategy: Conduct local needs assessment** | | | | |
| Identify site-specific barriers to trial implementation | Variability in PrEP availability by site; need for explanatory videos in local languages; variable ART initiation timelines | Site readiness surveys; barrier/facilitator assessments for ART initiation, lab tests, and sample shipments | **Feasibility**: Qualitative barrier/facilitator themes identified ^5^; |  |
| **ERIC Strategy: Audit and provide feedback** | | | | |
| Evaluate recruitment strategies across sites | Wide variability in effective recruitment strategies across diverse communities and geographies | AMP Enhancing Enrollment & Retention initiative; Clinical Trials/Research Manager monitoring; standardized metrics to evaluate recruitment strategies | **Acceptability, Reach**: Survey reach [manuscripts in development; Andrasik, Castor, Scott, Gravett, et al.]; Diversity of community-informed strategies required ^3^ | Enrollment of target populations and demographic data (Table 2) |
| **ERIC Strategy: Build coalitions; use advisory boards** | | | | |
| Embed trial in local communities; build trust and partnership | Need for community trust; importance of culturally grounded engagement rooted in CBPR principles | Community Advisory Board (CAB) engagement; community champions; site-community partnerships; AMP animated videos | **Adoption, Reach**: Stakeholder engagement events held at each site; partnerships established with community members and local stakeholders via CBPR principles (see Supplementary Text) |  |
| **ERIC Strategy: Conduct educational meetings; ongoing training** | | | | |
| Ensure site staff competency in complex IV infusion delivery and informed consent | Complexity of IV bnAb administration; need for consistent informed consent processes across diverse languages and literacy levels | Pre-trial trainings (US, South Africa, Peru); stakeholder meetings with funded travel; informed consent and study product administration videos | **Fidelity**: Initial and refresher clinical safety trainings; monthly operations calls; biannual in-person meetings. | Low product administration error rates:  AMP Africa: 18/16807 (0.11%, 95%CI=0.07-0.17%)  AMP Americas/Europe: 36/23867 (0.15%, 95%CI=0.11-0.21%) |
| **ERIC Strategy: Promote adaptability; tailor strategies for feasibility and fidelity** | | | | |
| Optimize infusion delivery processes; address variable PrEP/ART access across sites | Prior HVTN 104 trial had lengthy infusion visits; inconsistent PrEP availability across sites and regions | Rapid Process Improvement (RPI; Fig. S1, Supplementary Text); Regional Medical Liaison (RML) program; Infusion-Related Reaction (IRR) management framework ^6^; provision of HIV prevention package including PrEP | **Feasibility, Fidelity**: Infusion duration by infusion number (Fig. S5) | <1% effective PrEP use in AMP Africa ^4^ 31.8% initiated oral PrEP during AMP Americas/Europe ^7^ 40.3% (95%CI=37.0-43.9%) person-years on detectable PrEP among AMP Americas/Europe participants ^1^. |
| **ERIC Strategy: Clinical supervision and decision support** | | | | |
| Ensure safety oversight for IV administration across geographically diverse sites | Risk of infusion-related reactions; need for standardized emergency response protocols across all sites | Clinical Safety Specialists (CSSs) and Regional Medical Liaisons (RMLs); Protocol Safety Review Team (PSRT)/Medical Monitor; BCLS/ACLS/ATLS certification; visit checklists, MOPs, SSPs | **Safety**: Zero hospitalizations for IRRs in either trial ^6^; 3.7% IRR incidence among bnAb recipients comparable to or better than mAb trial benchmarks ^6^. | Very low IRR rates:  AMP Africa: 111/16807 (0.66%, 95%CI=0.55-0.79%)  AMP Americas/Europe: 49/23867 (0.21%, 95%CI=0.16-0.27%) |
| **ERIC Strategy: Involve communities; obtain consumer input** | | | | |
| Ensure trial acceptability and reach among key and priority populations | Stigma; distrust of research among key populations; need for culturally relevant and multilingual materials | Multilingual informed consent videos (Supplement); targeted media campaigns; 4 animated videos (Supplement) developed through CBPR; AMP transgender substudies (US/Peru); annual community engagement reports | **Acceptability, Reach**: Successful enrollment of key populations (Table 2); very low enrollment refusal due to unwillingness to receive IV infusion (<3%, Fig. 2) | Low enrollment refusal suggests participant willingness to receive future IV bnAb products |
| **ERIC Strategy: Access funding; contract clinical services** | | | | |
| Secure resources for PrEP provision and participant support across diverse economic contexts | Heterogeneous funding landscapes; limited PrEP access in some regions; financial barriers to participant retention | Travel stipends; outreach funding; Gilead PrEP donation to US sites ^8^; site-specific ART initiation and PrEP SOPs | **Feasibility, Sustainability**: US: referral program with mail-order delivery; 28% of eligible participants had active PrEP prescription (range: 0–100% across sites); South America: Gilead-supported local PrEP Demonstration Project ^8^; Africa: site-specific ART/PrEP SOPs developed | Referral networks built for PrEP and ART initiation access for sustainability beyond trial participation. |
| **ERIC Strategy: Change physical structure; create clinical teams** | | | | |
| Build site infrastructure and referral networks to support IV delivery and long-term HIV prevention | Need for dedicated infusion infrastructure; variable ART/PrEP referral capacity across 46 sites | Infusion chairs, pumps, and emergency supplies; MOUs with advanced care facilities; pharmacy integration; PrEP/ART referral networks; RPI implementation | **Adoption, Sustainability**: PrEP/ART referral networks established across all 46 sites; standard-of-care PrEP workflow adopted as blueprint by Ministry of Health for expanded access and subsequent trials (e.g., MOSAICO, CoVPN 3008, ACTG trials) | **Sustainability**: Trial infrastructure leveraged for subsequent HIV prevention trials; Ministry of Health adoption of PrEP workflow model |

Table S2: IRB/EC approvals for HVTN 703/HPTN 081.

| **HVTN Site Name** | **DAIDS Site # & Network** | **IRBs/ECs that approved study** |
| --- | --- | --- |
| Blantyre CRS | 30301 HPTN | Malawi National Health Sciences Research Committee; Johns Hopkins Institutional Review Board |
| Cape Town - Groote Schuur HIV CRS | 31708 HPTN | University of Cape Town Research Ethics Committee |
| Durban - Botha’s Hill CRS | 31445 HVTN | South African Medical Research Council Ethics Committee |
| Durban – Chatsworth CRS | 30302 HVTN | South African Medical Research Council Ethics Committee |
| Durban - eThekwini CRS | 31422 HVTN | University of KwaZulu-Natal Biomedical Research Ethics Committee |
| Gaborone CRS | 12701 HPTN | Botswana Ministry of Health Research and Development Committee; Harvard IRB Office of Human Research Administration |
| Harare - Parirenyatwa CRS | 30313 HPTN | University of Zimbabwe Joint Research Ethics Committee |
| Harare - Seke South CRS | 30294 HVTN | University of Zimbabwe Joint Research Ethics Committee |
| Harare - Spilhaus CRS | 30314 HPTN | University of Zimbabwe Joint Research Ethics Committee |
| Johannesburg - Ward 21 CRS | 31966 HPTN | University of the Witwatersrand Human Research Ethics Committee |
| Kisumu - KEMRI/CDC Research and Public Health CRS | 31460 HPTN | Kenya Medical Research Institute National Ethical Review committee |
| Klerksdorp CRS | 30325 HVTN | University of the Witwatersrand Human Research Ethics Committee |
| Lilongwe - Malawi CRS | 12001 HPTN | Malawi National Health Sciences Research Committee; University of North Carolina Institutional Review Board |
| Mamelodi CRS | 31984 HVTN | University of the Witwatersrand Human Research Ethics Committee |
| Maputo, Polana Canico Health Research and Training Center Network CRS | 31796 HVTN | Mozambique INS Health Bioethics Institutional Committee; Mozambique National Health Bioethics Committee |
| Mbeya Medical Research Center CRS | 31800 HVTN | Mbeya Medical Research and Ethics Committee |
| Rustenburg CRS | 31684 HVTN | University of the Witwatersrand Human Research Ethics Committee |
| Soweto HVTN CRS | 30351 HVTN | University of the Witwatersrand Human Research Ethics Committee |
| Tembisa CRS | 31832 HVTN | University of the Witwatersrand Human Research Ethics Committee |
| Vulindlela CRS | 31448 HPTN | University of KwaZulu-Natal Biomedical Research Ethics Committee |

Table S3: IRB/EC approvals for HVTN 704/HPTN 085

| **HVTN Site Name** | **DAIDS Site # & Network** | **IRBs/ECs that approved study** |
| --- | --- | --- |
| Atlanta - Hope Clinic CRS | 31440 HVTN | Fred Hutchinson Cancer Research Center Institutional Review Board |
| Atlanta - Ponce de Leon Center CRS | 5802 HPTN | Fred Hutchinson Cancer Research Center Institutional Review Board |
| Boston – Brigham and Women’s Hospital Vaccine CRS | 30007 HVTN | Partners Institutional Review Board |
| Boston - Fenway Health CRS | 31785 HPTN | Fenway Institutional Review Board |
| Chapel Hill CRS | 3201 HPTN | Fred Hutchinson Cancer Research Center Institutional Review Board |
| Cleveland - Case CRS | 2501 HVTN | Fred Hutchinson Cancer Research Center Institutional Review Board |
| Columbia - Bronx Prevention Center CRS | 30261 HPTN | Fred Hutchinson Cancer Research Center Institutional Review Board |
| Columbia - Harlem Prevention Center CRS | 30276 HPTN | Fred Hutchinson Cancer Research Center Institutional Review Board |
| Columbia – NY Blood Center CRS | 31801 HVTN | Fred Hutchinson Cancer Research Center Institutional Review Board |
| Columbia - Physicians & Surgeons CRS | 30329 HVTN | Fred Hutchinson Cancer Research Center Institutional Review Board |
| Los Angeles – UCLA Vine Street CRS | 31607 HPTN | UCLA Office for Human Research Participant Protection |
| Nashville - Vanderbilt Vaccine CRS | 30352 HVTN | Vanderbilt Institutional Review Board |
| New Jersey Medical School CRC CRS | 31786 HPTN | Fred Hutchinson Cancer Research Center Institutional Review Board |
| Philadelphia - Penn Prevention CRS | 30310 HVTN | Fred Hutchinson Cancer Research Center Institutional Review Board |
| Rochester – Univ. of Rochester Vaccines to Prevent HIV Infection CRS | 31467 HVTN | Fred Hutchinson Cancer Research Center Institutional Review Board |
| San Francisco - Bridge HIV CRS | 30305 HVTN | Fred Hutchinson Cancer Research Center Institutional Review Board |
| Seattle Vaccine Trials Unit CRS | 30331 HVTN | Fred Hutchinson Cancer Research Center Institutional Review Board |
| Washington, DC – George Washington University CRS | 31608 HPTN | George Washington University Institutional Review Board |
| Iquitos- Asociacion Civil Selva Amazonica CRS | 30259 HPTN | Impacta Ethics Committee |
| Lima - Barranco CRS | 11301 HVTN | Impacta Ethics Committee |
| Lima - San Miguel CRS | 11302 HPTN | Impacta Ethics Committee |
| Lima – Via Libre CRS | 31909 HVTN | Via Libre Ethics Committee |
| Rio – IPEC-Fiocruz CRS | 12101 HPTN | Comitê de Ética em Pesquisa do Instituto de Pesquisa Clínica Evandro Chagas |
| Lausanne Vaccine and Immunotherapy Center CRS | 31439 HVTN | Centre Hospitalier Universitaire Saudois Institutional Review Board |
| Lima-San Marcos/CITBM CRS | 31970 HVTN | Via Libre Ethics Committee |
